# Maternal COVID-19 vaccination during pregnancy and autism spectrum disorder diagnosis in offspring: A population-based cohort study

**DOI:** 10.64898/2026.12.21.26371098

**Authors:** Maor Hamo, Leena Elbedour, Shahar Neeman, Gal Meiri, Idan Menashe, Dorit Shmueli

## Abstract

**Background:** Evidence on offspring neurodevelopment after maternal COVID-19 vaccination has largely relied on developmental screening rather than clinical diagnoses. We examined whether COVID-19 vaccination during pregnancy was associated with autism spectrum disorder (ASD) diagnosis in offspring and whether this association differed by timing of vaccination.

**Methods and findings:** This retrospective population-based cohort study used linked maternal and child electronic health records from Clalit Health Services in Israel. We included singleton live births at ≥24 weeks of gestation between February 1, 2021, and February 1, 2022. Children were followed from birth to ASD diagnosis, death, end of membership, or age 42 months, whichever came first. Exposure was ≥1 COVID-19 vaccine dose during pregnancy, categorized by trimester of first vaccination. Cox regression models estimated hazard ratios (HRs) with sequential covariate adjustment.

Among 93,916 children (47,988 [51.1%] male), 43,822 (46.7%) were exposed to maternal vaccination during pregnancy. ASD was diagnosed in 941/43,822 (2.15%) exposed and 816/50,094 (1.63%) unexposed children. The crude HR of 1.32 (95% CI 1.20-1.45) decreased to 1.17 (1.07–1.29) after adjustment for sociodemographic and familial characteristics and to 1.07 (0.97-1.19) after further adjustment for maternal, gestational, and offspring characteristics. Fully adjusted HRs were 1.14 (0.98-1.33), 1.03 (0.91-1.16), and 1.09 (0.95-1.27) for first-, second-, and third-trimester vaccination, respectively. Sensitivity analyses yielded similar estimates. Limitations include potential residual confounding, differential ASD ascertainment, and limited follow-up.

**Conclusions:** Maternal COVID-19 vaccination during pregnancy was not associated with offspring ASD diagnosis by age 42 months after covariate adjustment. These findings provide reassurance regarding early childhood ASD diagnoses. Longer follow-up is needed to evaluate later diagnoses.

**Author summary:** *Why was this study done?:*

- COVID-19 vaccination during pregnancy helps protect maternal health, but concerns about potential effects on children’s development may influence vaccination decisions.
- Previous studies have largely assessed early developmental screening results rather than diagnoses of autism spectrum disorder.

*What did the researchers do and find?:*

- We linked health records for 93,916 children born in Israel and their mothers, including 43,822 children whose mothers received COVID-19 vaccination during pregnancy.
- By the end of follow-up, 1,757 children had been diagnosed with autism spectrum disorder.
- Diagnoses were initially more frequent among children of vaccinated mothers, but the difference was substantially reduced after accounting for measured differences between the groups.

*What do these findings mean?:*

- The findings provide reassurance regarding early childhood autism diagnoses and illustrate why differences between vaccinated and unvaccinated populations matter when evaluating vaccine safety.
- Small increases in risk cannot be ruled out, and longer follow-up is needed to evaluate autism diagnoses made later in childhood.

## Introduction

Concerns about a link between vaccination and autism spectrum disorder (ASD), fueled in part by a subsequently retracted publication,^1^ persist despite evidence against an association between childhood vaccination and ASD.^2–4^ An updated World Health Organization evidence review similarly concluded that the most methodologically rigorous studies do not support a causal association.^5^ Evidence on maternal vaccination is more limited, although large cohort studies have found no increased risk of offspring ASD following maternal influenza vaccination after adjustment for potential confounders.^6–8^ Because vaccines and the timing of exposure differ, vaccine-specific studies of neurodevelopmental outcomes after vaccination during pregnancy remain important.

COVID-19 vaccination during pregnancy provides important maternal health benefits, and evidence on obstetric and neonatal outcomes has been reassuring.^9,10^ Israel launched its national vaccination campaign on December 19, 2020, with rapid uptake.^11^ During the study period, the Israeli Ministry of Health recommended vaccination for pregnant women in the second or third trimester and for those at increased risk of SARS-CoV-2 infection or severe COVID-19 in any trimester.^12^ The campaign and availability of linked maternal and child health records provided an opportunity to evaluate subsequent ASD diagnoses in a large population-based cohort.

Longer-term neurodevelopmental outcomes are less well characterized than obstetric and neonatal outcomes. Moreover, differences between vaccinated and unvaccinated populations may affect both vaccination uptake and the probability of an ASD diagnosis, complicating interpretation of observational associations. We therefore examined the association between maternal COVID-19 vaccination during pregnancy and offspring ASD diagnosis by age 42 months, including trimester-specific associations and the extent to which estimates changed after adjustment for measured covariates.

## Methods

### Study design and population

We conducted a retrospective cohort study of singleton live births at ≥24 weeks of gestation between February 1, 2021 (the date of the first delivery by a COVID-19-vaccinated mother), and February 1, 2022. Both the mother and child were required to be members of Clalit Health Services (CHS), Israel’s largest healthcare provider, serving more than half the population. We excluded children with documented genetic syndromes or other conditions considered to be associated with ASD, including Angelman syndrome, Noonan syndrome, Turner syndrome, Down syndrome, fragile X syndrome, Klinefelter syndrome, Williams syndrome, velocardiofacial syndrome, fetal alcohol syndrome, chromosomal anomalies (including anomalies of unspecified chromosomes), ciliary dyskinesia, tuberous sclerosis, agenesis of the corpus callosum, anencephaly, and similar anomalies. Eligible children were followed for up to 42 months. The cohort selection process is shown in Fig 1.

**Figure 1.**
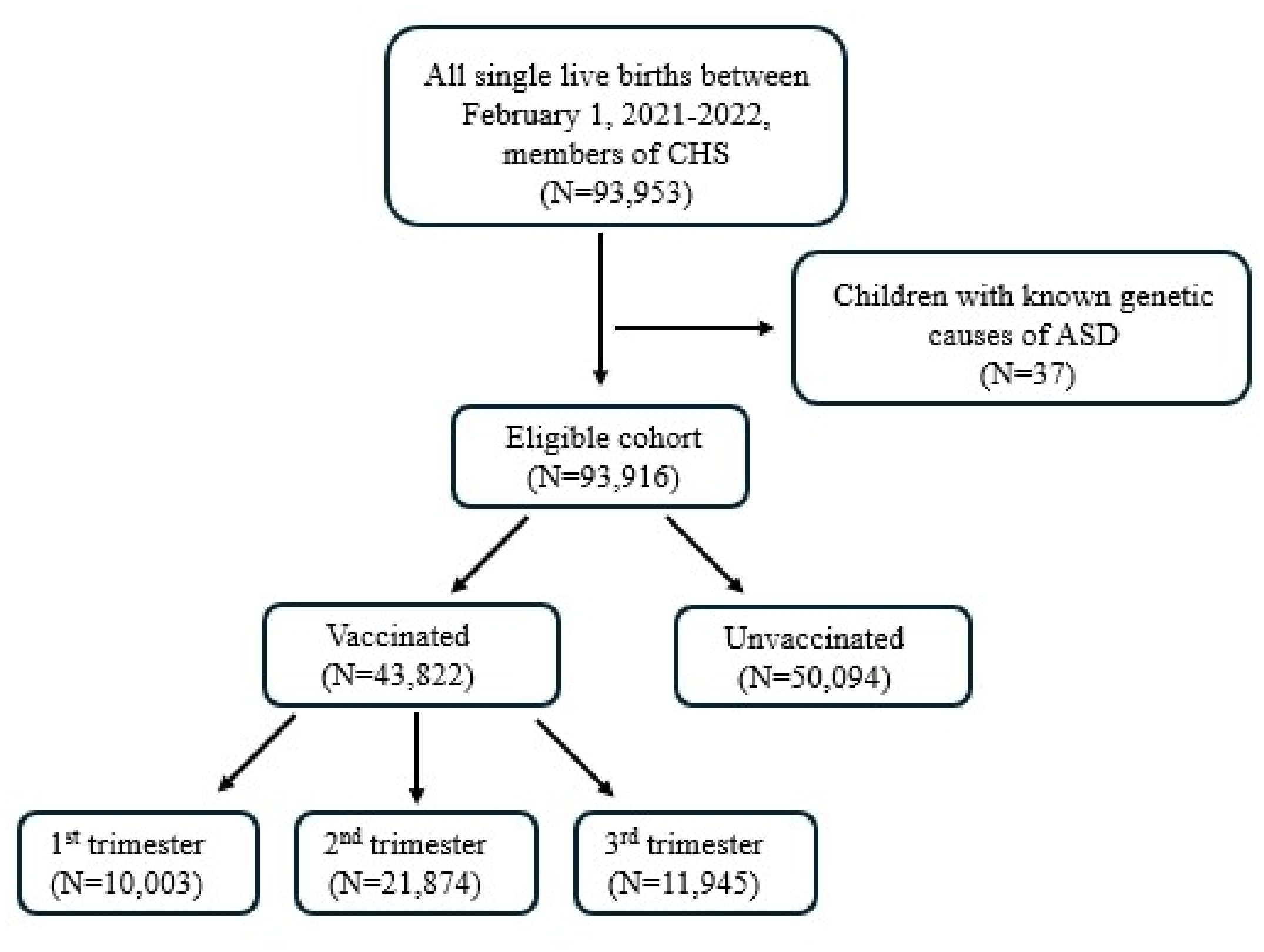
Flowchart of the study cohort and group ascertainment.

### Data sources and study variables

Data were extracted from linked maternal and child electronic health records within CHS. De-identified data were obtained using the MDClone system and analyzed within the CHS virtual desktop infrastructure (VDI).

The exposure was receipt of at least one documented COVID-19 vaccine dose between the estimated start of pregnancy (date of delivery minus gestational age at delivery) and delivery. Exposure timing was classified by the trimester of the first dose received during the index pregnancy. Children whose mothers received no COVID-19 vaccine dose during pregnancy constituted the reference group, including those whose mothers had been vaccinated exclusively before pregnancy. The outcome was a clinically documented ASD diagnosis in the CHS database. ASD is recorded as a chronic condition in CHS, and formal diagnosis is required to access state-funded ASD-related health services, providing an incentive for documentation. Nevertheless, the timing and completeness of diagnosis may vary between population groups. Maternal, gestational, and offspring characteristics were obtained as candidate covariates.

### Statistical analysis

Maternal and child characteristics were compared by maternal vaccination status and offspring ASD diagnosis using Pearson’s chi-square test for categorical variables and the Wilcoxon rank-sum test for maternal age (Tables 1 and 2). Univariate associations with exposure and outcome informed covariate selection. Kaplan–Meier curves were used to describe cumulative ASD diagnosis by exposure group, and curves were compared using log-rank tests. Follow-up began at birth and ended at the first recorded ASD diagnosis, death, end of CHS membership, or age 42 months, whichever occurred first.

**Table 1.** Characteristics of the study population according to maternal COVID-19 vaccination status during pregnancy.

| **Variable** | **Unvaccinated (N=50,094)** | **Vaccinated (N=43,822)** | **Total ( N=93,916)** | **P-value<sup>1</sup>** |
|---|---|---|---|---|
| **SOCIO-DEMOGRAPHIC CHARACTERISTICS** |  |  |  |  |
| **Maternal age, median (IQR)** | 30.0 (25.9, 34.2) | 31.7 (28.0, 35.3) | 30.8 (26.9, 34.8) | <0.001 |
| **Child sex** |  |  |  |  |
| Male | 25,510 (50.9%) | 22,478 (51.3%) | 47,988 (51.1%) | 0.258 |
| Female | 24,584 (49.1%) | 21,344 (48.7%) | 45,928 (48.9%) |  |
| **Population sector** |  |  |  |  |
| General | 26,877 (53.7%) | 28,211 (64.4%) | 55,088 (58.7%) | <0.001 |
| Arab | 8,759 (17.5%) | 5,965 (13.6%) | 14,724 (15.7%) |  |
| Bedouin | 7,579 (15.1%) | 1,873 (4.3%) | 9,452 (10.1%) |  |
| Religious | 6,879 (13.7%) | 7,773 (17.7%) | 14,652 (15.6%) |  |
| **District** |  |  |  |  |
| South | 13,883 (27.7%) | 6,800 (15.5%) | 20,683 (22.0%) | <0.001 |
| Center | 20,309 (40.5%) | 21,326 (48.7%) | 41,635 (44.3%) |  |
| Jerusalem | 5,497 (11.0%) | 5,459 (12.5%) | 10,956 (11.7%) |  |
| North | 10,360 (20.7%) | 10,228 (23.3%) | 20,588 (21.9%) |  |
| Unknown | 45 (0.1%) | 9 (<0.1%) | 54 (0.1%) |  |
| **MATERNAL MEDICAL HISTORY** |  |  |  |  |
| **BMI group** |  |  |  |  |
| Underweight | 3,035 (6.1%) | 2,763 (6.3%) | 5,798 (6.2%) | <0.001 |
| Normal weight | 28,284 (56.5%) | 28,590 (65.2%) | 56,874 (60.5%) |  |
| Overweight | 11,816 (23.6%) | 7,907 (18.0%) | 19,723 (21.0%) |  |
| Obese | 6,959 (13.9%) | 4,562 (10.4%) | 11,521 (12.3%) |  |
| **Smoking status** |  |  |  |  |
| Non-smoker | 38,354 (76.6%) | 39,019 (89.0%) | 77,373 (82.4%) | <0.001 |
| Smoker | 11,740 (23.4%) | 4,803 (11.0%) | 16,543 (17.6%) |  |
| **Epilepsy** | 419 (0.8%) | 400 (0.9%) | 819 (0.9%) | 0.200 |
| **Severe asthma** | 21 (<0.1%) | 18 (<0.1%) | 39 (<0.1%) | 0.900 |
| **Inflammatory bowel disease** | 332 (0.7%) | 446 (1.0%) | 778 (0.8%) | <0.001 |
| **Diabetes mellitus** | 332 (0.7%) | 348 (0.8%) | 680 (0.7%) | 0.018 |
| **Hypertension** | 1,213 (2.4%) | 1,183 (2.7%) | 2,396 (2.6%) | 0.007 |
| **Heart failure / pulmonary hypertension** | 47 (0.1%) | 34 (0.1%) | 81 (0.1%) | 0.398 |
| **Sibling diagnosed with ASD** | 452 (0.9%) | 375 (0.9%) | 827 (0.9%) | 0.446 |
| **CHARACTERISTICS OF PREGNANCY AND CHILDBIRTH** |  |  |  |  |
| **Maternal COVID-19 infection** | 7,813 (15.6%) | 2,454 (5.6%) | 10,267 (10.9%) | <0.001 |
| **Maternal influenza vaccination status during pregnancy** |  |  |  |  |
| Not vaccinated | 43,377 (86.6%) | 30,813 (70.3%) | 74,190 (79.0%) | <0.001 |
| Vaccinated | 6,717 (13.4%) | 13,009 (29.7%) | 19,726 (21.0%) |  |
| **Gestational age, weeks** |  |  |  |  |
| <37 | 2,825 (5.6%) | 2,243 (5.1%) | 5,068 (5.4%) | <0.001 |
| ≥37 | 47,269 (94.4%) | 41,579 (94.9%) | 88,848 (94.6%) |  |
| **Birth weight group** |  |  |  |  |
| VLBW (<1500 g) | 398 (0.8%) | 179 (0.4%) | 577 (0.6%) | <0.001 |
| LBW (1500-2499 g) | 2,633 (5.3%) | 2,105 (4.8%) | 4,738 (5.0%) |  |
| Normal birth weight (2500-3999 g) | 44,473 (88.8%) | 39,281 (89.6%) | 83,754 (89.2%) |  |
| High birth weight (≥4,000 g) | 2,590 (5.2%) | 2,257 (5.2%) | 4,847 (5.2%) |  |

**IQR, interquartile range; BMI, body mass index; ASD, autism spectrum disorder; VLBW, very low birth weight; LBW, low birth weight; IBD, inflammatory bowel disease. P-values were calculated using Pearson’s χ<sup>2</sup> test for categorical variables and the Wilcoxon rank-sum test for maternal age.**

**Table 2.** Characteristics of children with and without ASD.

| **Variable** | **Without ASD (N=92,159)** | **With ASD (N=1,757)** | **Total ( N=93,916)** | **P-value<sup>2</sup>** |
|---|---|---|---|---|
| **SOCIO-DEMOGRAPHIC CHARACTERISTICS** |  |  |  |  |
| **Maternal age, median (IQR)** | 30.8 (26.9, 34.8) | 32.1 (27.9, 36.3) | 30.8 (26.9, 34.8) | <0.001 |
| **Child Sex** |  |  |  |  |
| Male | 46,688 (50.7%) | 1,300 (74.0%) | 47,988 (51.1%) | <0.001 |
| Female | 45,471 (49.3%) | 457 (26.0%) | 45,928 (48.9%) |  |
| **Population sector** |  |  |  |  |
| General | 53,721 (58.3%) | 1,367 (77.8%) | 55,088 (58.7%) | <0.001 |
| Arab | 14,513 (15.7%) | 211 (12.0%) | 14,724 (15.7%) |  |
| Bedouin | 9,404 (10.2%) | 48 (2.7%) | 9,452 (10.1%) |  |
| Religious | 14,521 (15.8%) | 131 (7.5%) | 14,652 (15.6%) |  |
| **District** |  |  |  |  |
| South | 20,372 (22.1%) | 311 (17.7%) | 20,683 (22.0%) | <0.001 |
| Center | 40,682 (44.1%) | 953 (54.2%) | 41,635 (44.3%) |  |
| Jerusalem | 10,848 (11.8%) | 108 (6.2%) | 10,956 (11.7%) |  |
| North | 20,203 (21.9%) | 385 (21.9%) | 20,588 (21.9%) |  |
| Unknown | 54 (0.1%) | 0 (0.0%) | 54 (0.1%) |  |
| **MATERNAL MEDICAL HISTORY** |  |  |  |  |
| **BMI group** |  |  |  |  |
| Underweight | 5,665 (6.1%) | 133 (7.6%) | 5,798 (6.2%) | <0.001 |
| Normal weight | 55,973 (60.7%) | 901 (51.3%) | 56,874 (60.5%) |  |
| Overweight | 19,326 (21.0%) | 397 (22.6%) | 19,723 (21.0%) |  |
| Obese | 11,195 (12.2%) | 326 (18.5%) | 11,521 (12.3%) |  |
| **History of smoking** |  |  |  |  |
| Non-smoker | 76,251 (82.7%) | 1,122 (63.9%) | 77,373 (82.4%) | <0.001 |
| Smoker | 15,908 (17.3%) | 635 (36.1%) | 16,543 (17.6%) |  |
| **Epilepsy** | 790 (0.9%) | 29 (1.7%) | 819 (0.9%) | <0.001 |
| **Severe asthma** | 35 (<0.1%) | 4 (0.2%) | 39 (<0.1%) | <0.001 |
| **Inflammatory bowel disease** | 760 (0.8%) | 18 (1.0%) | 778 (0.8%) | 0.360 |
| **Diabetes mellitus** | 653 (0.7%) | 27 (1.5%) | 680 (0.7%) | <0.001 |
| **Hypertension** | 2,335 (2.5%) | 61 (3.5%) | 2,396 (2.6%) | 0.013 |
| **Heart failure / pulmonary hypertension** | 78 (0.1%) | 3 (0.2%) | 81 (0.1%) | 0.223 |
| **Sibling diagnosed with ASD** | 726 (0.8%) | 101 (5.7%) | 827 (0.9%) | <0.001 |
| **CHARACTERISTICS OF PREGNANCY AND CHILDBIRTH** |  |  |  |  |
| **Maternal COVID-19 infection** | 9,977 (10.8%) | 290 (16.5%) | 10,267 (10.9%) | <0.001 |
| **Maternal influenza vaccination status during pregnancy** |  |  |  |  |
| Not vaccinated | 73,102 (79.3%) | 1,088 (61.9%) | 74,190 (79.0%) | <0.001 |
| Vaccinated | 19,057 (20.7%) | 669 (38.1%) | 19,726 (21.0%) |  |
| **Gestational age, weeks** |  |  |  |  |
| <37 | 4,922 (5.3%) | 146 (8.3%) | 5,068 (5.4%) | <0.001 |
| ≥37 | 87,237 (94.7%) | 1,611 (91.7%) | 88,848 (94.6%) |  |
| **Birth Weight Group** |  |  |  |  |
| VLBW (<1500 g) | 557 (0.6%) | 20 (1.1%) | 577 (0.6%) | <0.001 |
| LBW (1500-2499 g) | 4,609 (5.0%) | 129 (7.3%) | 4,738 (5.0%) |  |
| Normal birth weight (2500-3999 g) | 82,244 (89.2%) | 1,510 (86.0%) | 83,754 (89.2%) |  |
| High birth weight (≥4,000 g) | 4,749 (5.1%) | 98 (5.6%) | 4,847 (5.2%) |  |

**IQR, interquartile range; BMI, body mass index; ASD, autism spectrum disorder; VLBW, very low birth weight; LBW, low birth weight; IBD, inflammatory bowel disease. P-values were calculated using Pearson’s χ<sup>2</sup> test for categorical variables and the Wilcoxon rank-sum test for maternal age**

Cox proportional hazards regression was used to estimate HRs and 95% confidence intervals (CIs) for the association between maternal COVID-19 vaccination and offspring ASD diagnosis. Model 0 included vaccination status only. Model 1 additionally included maternal age, child sex, population sector, residential district, and sibling ASD diagnosis. Model 2 additionally included maternal body mass index, smoking status, influenza vaccination during pregnancy, documented COVID-19 infection during pregnancy, gestational age, birth weight category, epilepsy, severe asthma, heart failure/pulmonary hypertension, inflammatory bowel disease, hypertension, and diabetes mellitus (Table 3). Associations were examined for vaccination at any time during pregnancy and by trimester of first vaccination during pregnancy (weeks 1–13, weeks 14–26, and week 27 to delivery), using children unexposed during pregnancy as the reference group.

**Table 3.** Maternal COVID-19 Vaccination During Pregnancy and Risk of ASD in Offspring: Cox Proportional Hazards Regression Analyses.

|  | **Exposure Period** |  |  |  | **Unexposed During Pregnancy** |
| Variable | **Anytime During Pregnancy** | **1st Trimester** | **2nd Trimester** | **3rd Trimester** |  |
|---|---|---|---|---|---|
| Total No. | 43,822 | 10,003 | 21,874 | 11,945 | 50,094 |
| ASD cases, No. (%) | 941 (2.15) | 227 (2.27) | 462 (2.11) | 252 (2.11) | 816 (1.63) |
| Model 0<sup>a</sup>; HR (95% CI) | 1.32 (1.20-1.45) | 1.40 (1.21-1.62) | 1.30 (1.16-1.46) | 1.30 (1.13-1.49) | Reference |
| Model 1<sup>b</sup>; HR (95% CI) | 1.17 (1.07-1.29) | 1.26 (1.08-1.46) | 1.13 (1.00-1.27) | 1.18 (1.01-1.36) | Reference |
| Model 2<sup>c</sup>; HR (95% CI) | 1.07 (0.97-1.19) | 1.14 (0.98-1.33) | 1.03 (0.91-1.16) | 1.09 (0.95-1.27) | Reference |
| Model 3<sup>d</sup>; HR (95% CI) | 1.05 (0.94-1.17) | 1.15 (0.98-1.34) | 0.99 (0.87-1.13) | 1.07 (0.90-1.28) | Reference |
| Model 4<sup>e.</sup>, HR (95% CI) | 1.08 (0.98-1.19) | 1.15 (0.99-1.34) | 1.03 (0.92-1.17) | 1.10 (0.95-1.28) | Reference |

a Null unadjusted model.
b Partially adjusted model for maternal age, child sex, population sector and residential district, sibling with ASD.
c Fully adjusted model for maternal age, child sex, population sector, residential district, sibling with ASD, BMI, smoking status, influenza vaccination status during pregnancy, COVID-19 infection during pregnancy, gestational age, birth weight category, epilepsy, severe asthma, HF/PHTN, IBD, hypertension, diabetes mellitus.
d Fully adjusted model excluding 19,726 mothers documented as having received influenza vaccination during pregnancy. Adjusted for the same covariates as Model 2, except influenza vaccination status (n = 74,190 mothers; ASD cases = 1,088).
e Fully adjusted model excluding 1,866 children whose mothers received COVID-19 vaccination exclusively before pregnancy. Adjusted for the same covariates as Model 2 (n =92,050 mothers; ASD cases = 1,713).

Sensitivity analyses repeated Model 2 after excluding children whose mothers received influenza vaccination during pregnancy (Model 3; omitting influenza vaccination from the covariates) and after excluding children whose mothers received COVID-19 vaccination exclusively before pregnancy (Model 4). Additional analyses examined associations by population sector, residential district, and number of maternal COVID-19 vaccine doses.

### Ethics

The research protocol was approved by the SUMC Helsinki Committee (SOR #0244-23).

### Funding

The study received no specific funding.

### Use of AI Disclosure

The authors used ChatGPT/Codex (OpenAI; [GPT-6 Astra]) to assist with drafting and revising portions of the manuscript for clarity, grammar, and organization. AI assistance affected manuscript wording. It was not used to collect or process study data, perform statistical analyses, or generate study results, tables, or figures. The authors reviewed and edited all AI-assisted text. The authors retain full responsibility for the accuracy, integrity, and originality of the final manuscript and supporting materials.

## Results

The cohort comprised 93,916 singleton live births, including 47,988 (51.1%) male children. Of these, 43,822 (46.7%) were exposed to maternal COVID-19 vaccination during pregnancy and 50,094 (53.3%) were unexposed. Among exposed children, the first maternal dose during pregnancy was administered in the first trimester for 10,003, the second trimester for 21,874, and the third trimester for 11,945 (Fig 1).

Maternal vaccination uptake differed across sociodemographic and clinical characteristics (Table 1). Vaccinated mothers were older than unvaccinated mothers (median [IQR], 31.7 [28.0–35.3] versus 30.0 [25.9–34.2] years). The general population sector accounted for 64.4% of vaccinated versus 53.7% of unvaccinated mothers, whereas the Bedouin sector accounted for 4.3% versus 15.1%, respectively. The southern district accounted for 15.5% versus 27.7%. Influenza vaccination during pregnancy was more common among mothers vaccinated against COVID-19 (29.7% versus 13.4%), whereas documented SARS-CoV-2 infection was less common (5.6% versus 15.6%).

By the end of follow-up, 1,757 children (1.9%) had a recorded ASD diagnosis (Table 2). Compared with children without a recorded diagnosis, those with ASD were more often male (74.0% versus 50.7%), had older mothers (median [IQR], 32.1 [27.9–36.3] versus 30.8 [26.9–34.8] years), and more frequently had a sibling with ASD (5.7% versus 0.8%). The distribution of population sector and residential district also differed: children with ASD were less frequently from the Arab (12.0% versus 15.7%), Bedouin (2.7% versus 10.2%), or religious (7.5% versus 15.8%) sectors or the southern district (17.7% versus 22.1%). Maternal obesity, smoking, preterm birth, and low birth weight were more common among children with recorded ASD.

During follow-up, ASD was diagnosed in 941 of 43,822 exposed children (2.15%) and 816 of 50,094 unexposed children (1.63%), a crude difference of 0.52 percentage points (Table 3). These proportions are unadjusted and do not account for censoring. Kaplan–Meier curves showed a higher cumulative probability of recorded ASD diagnosis among exposed children (log-rank p<0.001; Fig 2A). This pattern was observed for each trimester of first vaccination compared with no vaccination during pregnancy (pairwise log-rank p<0.001 for each comparison), with the highest observed cumulative probability following first-trimester vaccination (Fig 2B).

**Figure 2.**
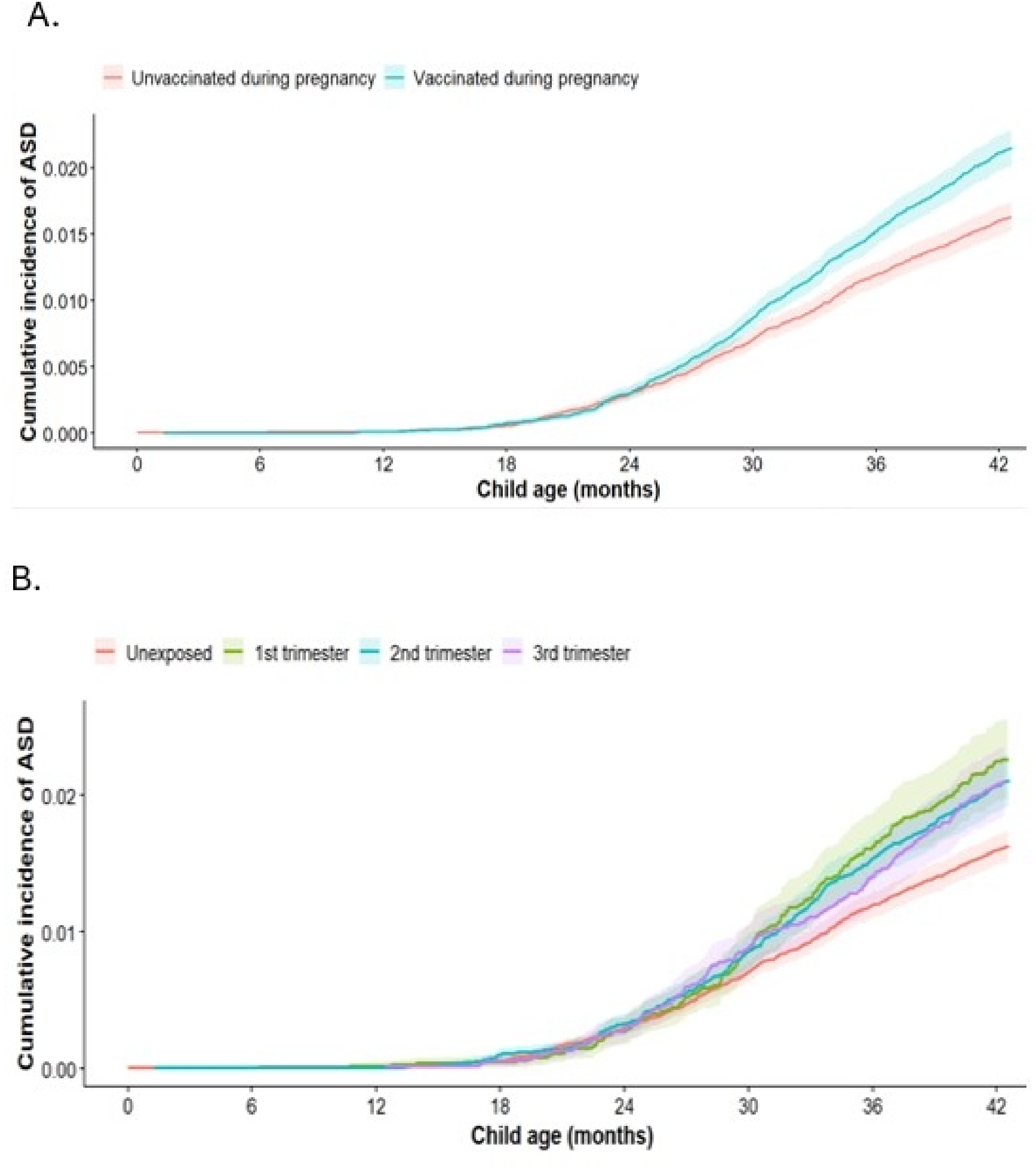
Cumulative incidence of ASD in offspring according to maternal COVID-19 vaccination during pregnancy. (A) Kaplan Meier curves comparing the cumulative ASD incidence among offspring of mothers vaccinated and unvaccinated against Covid-19 at any time during pregnancy. (B) Kaplan Meier curves comparing the cumulative ASD incidence according to the trimester of maternal COVID-19 vaccination relative to offspring of unvaccinated mothers. Shaded areas represent 95% confidence intervals. Follow-up was standardized to 42 months.

The crude HR for ASD diagnosis associated with vaccination at any time during pregnancy was 1.32 (95% CI 1.20–1.45). Adjustment for sociodemographic and familial characteristics reduced the estimate to 1.17 (1.07–1.29; Model 1), and further adjustment reduced it to 1.07 (0.97–1.19; Model 2). The corresponding crude HRs by trimester of first vaccination were 1.40 (1.21–1.62), 1.30 (1.16–1.46), and 1.30 (1.13–1.49); fully adjusted HRs were 1.14 (0.98–1.33), 1.03 (0.91–1.16), and 1.09 (0.95–1.27), respectively (Table 3). The fully adjusted CIs included 1.00 for all exposure periods. The overall adjusted HR was 1.05 (95% CI 0.94–1.17) after excluding the 19,726 children whose mothers had received influenza vaccination during pregnancy (Model 3) and 1.08 (0.98–1.19) after excluding the 1,866 children whose mothers received COVID-19 vaccination exclusively before pregnancy (Model 4). Trimester-specific estimates were also similar to those of the primary analysis (Table 3). Additional analyses by population sector, residential district, and number of maternal vaccine doses found no statistically significant associations (Table S1); absence of statistical significance does not establish equivalence across subgroups.

## Discussion

In this population-based cohort of 93,916 children, the initially higher hazard of ASD diagnosis among offspring of mothers vaccinated against COVID-19 during pregnancy was substantially attenuated after adjustment for measured sociodemographic, familial, maternal, gestational, and offspring characteristics. The fully adjusted overall HR was close to the null, and findings were broadly consistent across vaccination trimesters and sensitivity analyses. Maternal vaccination uptake was 46.7%, and 72.7% of vaccinated mothers received more than one dose during pregnancy. This uptake was within the 20%–68% range reported in four Israeli studies conducted during a comparable period.^13–16^

These findings extend previous evidence from prospective cohorts that found no association between prenatal COVID-19 vaccination and abnormal developmental screening results at 12 and 18 months,^17,18^ and from a study reporting similar neurodevelopmental scores at 18 and 30 months in exposed and unexposed children.^19^ A study of preschool neurodevelopment similarly reported no evidence of an association.^20^ Unlike screening measures, clinically documented ASD diagnoses capture a distinct outcome with direct implications for healthcare and service needs. Our findings therefore complement, rather than replace, those of earlier developmental studies. The overall CI is compatible with a modest increase in the hazard of early ASD diagnosis, and trimester-specific estimates are less precise.

A particularly important finding was the marked variation in both vaccination uptake and recorded ASD diagnoses across population sectors and residential districts. Previous Israeli studies reported sociodemographic disparities in COVID-19 vaccination uptake, including differences by population group and socioeconomic status.^21,22^ Similar patterns have been reported for influenza and human papillomavirus vaccination.^23^ Access to developmental assessment and the timing and likelihood of ASD diagnosis also vary across population groups.^24^ These patterns could contribute to an apparent association between maternal vaccination and recorded ASD diagnoses even in the absence of a causal effect. The attenuation after Model 1 adjustment is consistent with this explanation, although it cannot establish the extent to which confounding or differential ascertainment accounted for the association. This issue has broader relevance for observational studies of maternal immunization and childhood outcomes, especially where healthcare access and vaccination coverage differ systematically across populations.

Strengths include the large population-based cohort, linkage of routinely collected maternal and child healthcare records, direct assessment of documented vaccination and ASD diagnoses, and the ability to distinguish the timing of the first vaccine dose during pregnancy. Sequential modeling and sensitivity analyses enabled assessment of how the estimates changed with adjustment and alternative exposure-related exclusions. The findings can inform clinical discussions about maternal immunization while emphasizing the importance of equitable access to both vaccination and developmental assessment.

Several limitations warrant consideration. First, the study was restricted to CHS members and singleton live births at ≥24 weeks of gestation without specified syndromes or conditions, which may limit generalizability. CHS nonetheless serves more than half of Israel’s population.^25^ Second, asymptomatic or unreported maternal SARS-CoV-2 infections may have been missed. A meta-analysis estimated that 40.5% of confirmed infections were asymptomatic,^26^ whereas 10.9% of women in our cohort had a documented infection during pregnancy. Incomplete infection ascertainment may have contributed to residual confounding or exposure-related misclassification. Third, the observational design does not establish causality. Residual confounding by socioeconomic circumstances, healthcare-seeking behavior, and calendar time is possible. Vaccination availability changed during the study period, and trimester-specific comparisons may differ in opportunity for vaccination. Moreover, infection during pregnancy, gestational age, and birth weight may be downstream of vaccination; their inclusion in Model 2 could introduce overadjustment or selection bias, depending on the underlying causal structure. Thus, Model 2 should not be interpreted as an estimate of a causal total effect. Maternal immune responses to infection and vaccination may differ in magnitude, duration, and inflammatory profile,^27,28^ so findings concerning maternal infection cannot be directly extrapolated to vaccination. Finally, follow-up ended by 42 months of age. Differential access to diagnostic services and later diagnosis may affect outcome ascertainment.^29^ Children diagnosed later may differ in clinical presentation and etiology from those diagnosed earlier.^30^ The findings therefore primarily concern early recorded ASD diagnoses, not all neurodevelopmental outcomes or ASD diagnosed throughout childhood.

## Conclusions

In this large cohort, maternal COVID-19 vaccination during pregnancy was not clearly associated with offspring ASD diagnosis by age 42 months after adjustment for measured characteristics. The findings provide reassurance for clinical counselling in the context of the established maternal health benefits of COVID-19 vaccination, but do not rule out modest associations or effects on later-diagnosed ASD. They also underscore the importance of sociodemographic disparities and diagnostic ascertainment in observational vaccine safety research. Longer follow-up and studies in other populations are needed.

## Data Availability

The individual-level data underlying this study contain potentially identifiable health information and cannot be shared publicly due to ethical, legal, and institutional restrictions. De-identified data may be made available to qualified researchers upon reasonable request, subject to approval by the Soroka University Medical Center Institutional Review Board (IRB) and in accordance with institutional data access policies. Requests for data access should be directed to the Soroka University Medical Center IRB. The authors do not have special access privileges to these data, and external researchers may obtain access under the same conditions.

## Contributors

All authors critically reviewed and approved the final version of the manuscript. All authors had full access to the data and had full responsibility for the decision to submit for publication.

## Data availability

Individual-level data are not publicly available because of patient confidentiality and institutional data protection regulations. Access to the data is subject to approval by Clalit Health Services.

